# From periphery to brain in chronic low back pain: The relation of sensitization and resting-state functional connectivity

**DOI:** 10.64898/2026.12.03.26369498

**Authors:** Madeleine Hau, Laura Sirucek, Iara De Schoenmacker, Paulina Simonne Scheuren, Robin Lütolf, Lindsay Mary Gorrell, Anke Langenfeld, Brigitte Wirth, Christian F. Beckmann, Michèle Hubli, Petra Schweinhardt

## Abstract

Chronic low back pain (cLBP) involves sensitization at different levels of the nociceptive system, supposedly reflected by different proxy measures. Hypersensitivities in patients’ most painful (MP) area might indicate peripheral sensitization; in a pain-free adjacent (AD) area spinal sensitization, and hypersensitivity in remote (CON) areas and pain catastrophizing (PCS) might indicate supraspinal sensitization. Cerebral resting-state functional connectivity (rsFC) has been linked to widespread pain, but it remains unclear if rsFC specifically reflects supraspinal sensitization or sensitization across the nociceptive system. This study investigated associations between indicators of peripheral, spinal, and supraspinal sensitization and rsFC in cLBP patients. Forty-five cLBP patients and age- and sex-matched healthy controls completed resting-state fMRI (3T, whole-brain, TR: 0.846s, 2.2mm isotropic voxels, 12min), quantitative sensory testing (QST) in MP, AD and CON, and questionnaires. QST and questionnaire measures significantly different between patients and controls were correlated with patients’ rsFC.

Patients and controls differed in mechanical hypersensitivity in CON and in PCS scores, both indicative of supraspinal sensitization. Hypersensitivity in CON was associated with higher rsFC of the default mode network, the middle occipital gyrus, the anterior insula, and the dorsal attention network. No associations were found for AD or MP. Higher PCS scores were associated with higher rsFC of the sensorimotor network.

These findings suggest that rsFC is related to supraspinal sensitization, whereas no associations with spinal or peripheral sensitization were observed. This highlights the importance of distinguishing sensitization levels. Hypersensitivity and pain catastrophizing were associated with different resting-state networks, suggesting they may reflect distinct aspects of supraspinal sensitization.

## Introduction

Chronic low back pain (cLBP) is a challenging health condition affecting about 20% of the general population [4]. In many cases, the perceived pain cannot or only insufficiently be explained by specific underlying pathologies [4,35]. Persistent pain is thought to involve alterations in peripheral and central processing [7,15,22], such as sensitization. Sensitization is a neurophysiological phenomenon characterized by an increased responsiveness of nociceptive neurons [29], which can occur at peripheral, spinal and supraspinal levels [19,22]. In clinical populations, psychophysical assessments, such as quantitative sensory testing (QST) [49] performed at different body areas, can be utilized as proxy measure to identify and distinguish between sensitization at different levels of the nociceptive system [3,56]. Peripheral sensitization is well described as a consequence of tissue injury and local inflammation leading to lowered receptor thresholds at the nociceptive terminals [32]. As this phenomenon is restricted to the site of injury [27], peripheral sensitization contributes to hypersensitivity at a primary site [12,32], which may be approximated with the patient’s most painful area (MP) in musculoskeletal pain [11,21,45]. In contrast, mechanical hypersensitivity in a pain-free area surrounding the primary site aligns with the concept of secondary hyperalgesia [38]. Secondary hyperalgesia has been demonstrated for experimentally-induced sensitization, and indicates spinal sensitization [23,33]. Furthermore, sensitization at supraspinal levels is suggested to affect pain sensitivity across the whole body (including primary and secondary sites), thereby facilitating widespread pain and hypersensitivity in remote, pain-free body areas (CON) that cannot be explained by the involvement of local structures [3,22]. Using these proxy measures, a previous study by our group observed indicators of spinal sensitization in cLBP patients [56]. Considering the strong psychological component in chronic pain conditions, it is not surprising that psychological factors have also been associated with sensitization [72]. In particular, experimentally-induced pain catastrophizing has been shown to increase dynamic allodynia [63], and pain catastrophizing scores have been associated with spatial extent of pain [5]. This suggests that pain catastrophizing is related to sensitization, most likely on supraspinal levels. A task-free approach to assess possible effects on brain organization involved in supraspinal alterations, such as sensitization, might be functional magnetic resonance imaging (fMRI) and in particular resting-state functional connectivity (rsFC). Interestingly, it has been shown that widespread pain is related to alterations in salience networks and sensorimotor brain regions [37], indicating that rsFC alterations in chronic pain might indeed be related to supraspinal sensitization. However, it remains unclear whether rsFC is specifically related to supraspinal processes or, whether downstream sensitization affects the supraspinal level, such that rsFC reflects sensitization across the nociceptive system more generally. Therefore, the present study aimed to assess whether rsFC is related to indicators of peripheral, spinal, and/or supraspinal sensitization in cLBP patients. To this end, cLBP patients underwent whole-brain resting-state fMRI, psychophysical assessments at three different body areas, and psychological questionnaires to analyze the relationship between rsFC and indicators for sensitization at different levels of the nociceptive system.

## Methods

### 1. General information

The present study is part of the Clinical Research Priority Program (CRPP) Pain (https://www.crpp-pain.uzh.ch/en.html), investigating pain phenotypes across different chronic pain conditions in comparison to healthy controls. The CRPP Pain project comprised three study visits, lasting approx. 3h each, including psychophysical, neurophysiological and MRI assessments. The study was preregistered on clinicaltrials.gov (NCT02138344 and NCT04433299), obtained ethical approval by the local ethics board (EK-04/2006/PB_2016-02051 and PB_2019-00136) and was performed according to the guidelines of the Helsinki Declaration. All participants gave their written informed consent before participation. The QST data and a secondary analysis of the rsFC data are reported in separate manuscripts [25,56], and the present sample represents a subsample comprising those patients who completed the psychophysical and MRI assessments.

### 2. Study overview

CLBP patients and healthy controls underwent psychophysical assessments at three different body areas, an MRI session including structural and whole-brain functional resting-state scan and completed several questionnaires, including depression and anxiety scores derived from Hospital anxiety and depression scale (HADS). The psychophysical assessments were conducted during the first study visit, the MRI session during the third visit, on average 10 days later. Questionnaires were completed prior to the first study visit. Psychophysical and questionnaire measures previously associated with peripheral, spinal or supraspinal sensitization were first compared between cLBP patients and age- and sex-matched healthy controls to identify pathophysiologically meaningful indicators of sensitization, and then tested for associations with rsFC in patients.

### 3. Participants

Details on the recruitment and the exclusion criteria have been published previously [56]. In brief, cLBP patients and age- and sex-matched healthy controls aged between 18 and 80 years were recruited by word of mouth, online advertisement and the department’s policlinic. Inclusion criteria for patients were cLBP (≥ three months duration) as primary source of pain and without any signs for an underlying specific pathology or radiculopathy. Exclusion criteria included any chronic pain condition (except cLBP for the patients), any major medical or psychiatric condition, pregnancy or inability to follow study instructions, contraindications for MRI, as well as low back pain on more than 3 consecutive days in the last year for healthy controls.

### 4. Indicators for sensitization

Potential indicators of sensitization included psychophysical assessments of thermal and mechanical hypersensitivity in MP and CON and mechanical hypersensitivity in AD (defined as a statistically significant gain of function; see “6. Statistical Analysis”), as well as questionnaire measures of widespread pain and pain catastrophizing (Figure 1).

**Figure 1:**
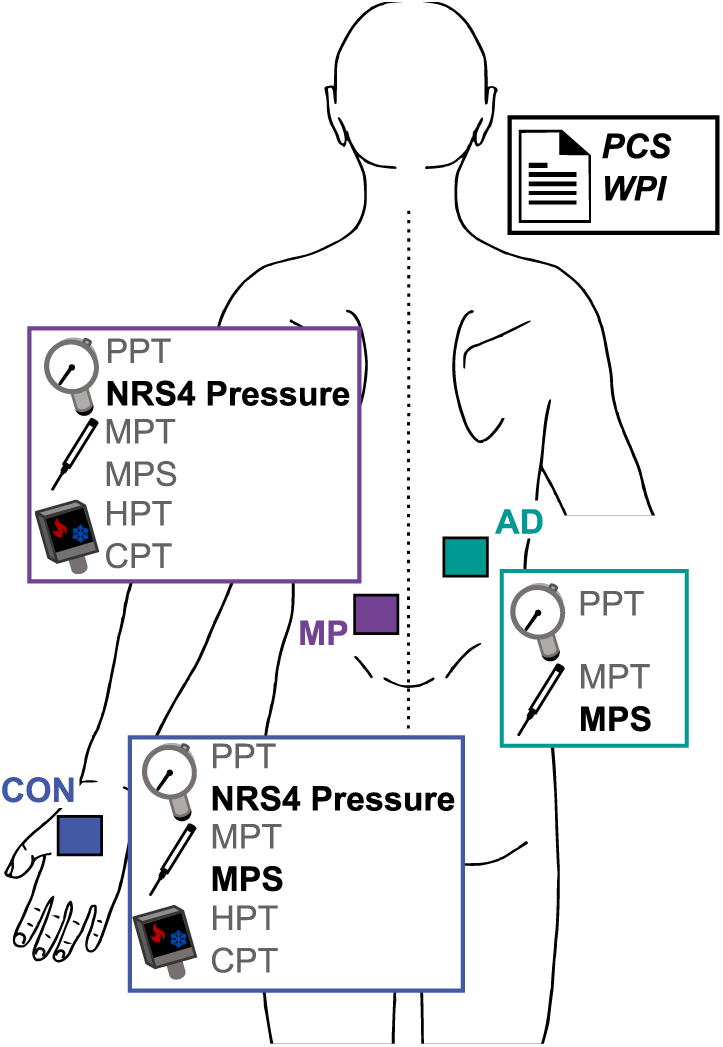
Overview of assessed indicators for sensitization. Displayed are psychophysical measures considered indicative of peripheral, spinal, and supraspinal sensitization when observed in MP, AD, and CON, respectively, as well as questionnaires indicative of supraspinal sensitization. Bold font indicates measures that differed significantly in patients compared to the ideal z-distribution or healthy controls (depending on the test used) and were therefore included in the rsFC analyses. Figure adapted from [56]. AD, adjacent area; CPT, cold pain threshold, CON, control area; HPT, heat pain threshold; MP, most painful area; MPS, mechanical pain sensitivity; MPT, mechanical pain threshold, NRS4 pressure, pressure needed to induce a pain rating of 4/10; PCS, pain catastrophizing scale, PPT, pressure pain threshold; WPI, widespread pain index.

#### 4.1. Psychophysical assessments

Psychophysical assessments were conducted in three body areas: the patient’s MP, AD, and CON (i.e., the non-dominant hand). These assessments included QST and suprathreshold pressure pain perception. The body areas were determined during a clinical examination (for details see [56]) and the healthy controls were tested in the same areas as the patient they were individually matched to.

##### 4.1.1. Quantitative sensory testing

A full QST battery according to the standardized protocol of the German Research Network on Neuropathic Pain (DFNS) was performed in MP only. Due to time constraints of the larger project and because no sensory loss was expected in AD and CON, a reduced testing battery was performed in these areas focusing on sensory gain of function. The battery included pain thresholds for heat, cold, pressure and mechanical stimuli (HPT, CPT, PPT and MPT, respectively), as well as dynamic mechanical allodynia (DMA), and mechanical pain sensitivity (MPS). DMA and MPS were assessed with two instead of five blocks. The QST data was z-transformed to the age- and sex-matched healthy subjects [56]. Thermal and mechanical hypersensitivity, i.e., gain of function, in MP has been considered indicative of peripheral sensitization, mechanical hypersensitivity in AD of spinal sensitization, and thermal and mechanical hypersensitivity in CON of supraspinal sensitization [1,3,46,56,65].

##### 4.1.2. Supra-threshold pressure pain perception

A supra-threshold pressure stimulus that was individually adjusted to a target rating of 4 on an 11-point numerical rating scale (ranging from 0 (“not painful”), 1 (“first sensation of pain”) to 10 (“most intense pain tolerable”)), was examined in MP and CON. Pressure stimuli of 1s duration were applied using a hand-held algometer with a rubber tip of 1 cm in diameter (Pressure Algometer FDN 200 or FDN 100, Wagner Instruments, USA). Starting from PPT + 1kg/cm^2^, the intensity of pressure stimuli was in- or decreased, depending on the participant’s rating, until the target rating was reached. If the first rating was already within ± 0.5 of the target rating, the same stimulus intensity was repeated, to ensure consistency of the rating and to apply a similar number of stimuli across all participants. The amount of pressure needed to reach the target rating (“NRS4 pressure”), was used as a measure for supra-threshold pressure pain perception [24,42]. Thus, lower pressure values reflect higher pressure pain sensitivity and are indicative of peripheral (if observed in MP) or supraspinal sensitization (if observed in CON).

#### 4.2. Widespread pain

Widespread pain was assessed using the Widespread Pain Index (WPI) [71]. Patients reported whether they had experienced pain in each of 19 body regions during the past week. The total number of painful body regions was counted for each participant. A larger number of painful body regions was considered indicative of supraspinal sensitization [37,41].

#### 4.3. Pain catastrophizing

Pain catastrophizing was assessed using the Pain Catastrophizing Scale (PCS) [61]. Participants reported pain-related catastrophic thoughts and feelings on a 5-point Likert scale. A total PCS score was calculated for each participant. Higher PCS scores have been considered indicative of supraspinal sensitization [63].

#### 5. Neuroimaging

A detailed description of neuroimaging acquisition and preprocessing is available in [25] and is summarized in the following sections.

#### 5.1. Data acquisition

The MRI session included a 12 min whole-brain functional resting-state scan using a T2*-weighted echo-planar imaging (EPI) sequence (repetition time (TR): 846 ms, echo time (TE): 30 ms, voxel size: 2.2 mm isotropic, field of view: 210 mm, flip angle: 56°, 840 volumes, multiband acceleration factor: 6), a field map using a gradient echo sequence (TR: 649.0 ms, TE: 4.92 ms / 7.38 ms, voxel size: 2.2 mm isotropic, field of view: 210 mm) and a structural scan acquired on a 3 Tesla Siemens MAGNETOM Prisma scanner using a 32-channel head coil (Siemens Healthcare, Forchheim, Germany). Because the image contrast of the structural scan was deemed insufficient, this scan was not used for most subjects. Instead, a structural scan acquired during a second MR session, which was part of the larger project and also took place during the third study visit, was used for the preprocessing of the resting-state data. This scan was acquired on a 3 Tesla Philips Achieva scanner using a 7 min T1-weighted turbo field echo (TFE) sequence (TR: 8.1 ms, TE: 3.7 ms, inversion time (TI): 1014.77ms, voxel size: 1 mm isotropic, FOV: 240 mm, flip angle: 8°, number of TFE shots: 150; TFE shot duration: 1999.9 ms). For three subjects, who did not participate in the second MRI session, the structural scan acquired during the resting-state session was used. During the resting-state scan, participants were instructed to lie still with their eyes open, fixate on a cross, and let their minds wander. Immediately after the scan, participants rated the pain experienced during scanning on the same 11-point numerical rating scale described above. The total session lasted approximately 20 minutes.

#### 5.2. Preprocessing and analysis

The functional data was preprocessed and analyzed using FSL version 6.0.4 [30]. The preprocessing included motion correction and a high-pass temporal filter with a 2000 s cut-off to remove slow signal drifts. Denoising was conducted by performing an unrestricted Independent Component Analysis (ICA) on the single subject data using FSL MELODIC [10]. Subsequently, FSL’s supervised machine learning classifier FIX [50], pre-trained on the Human Connectome dataset [57], was used to identify the noise components, which were regressed out. The denoised functional data were registered to structural images using boundary-based registration (BBR), including a distortion correction using field maps, followed by non-linear normalization to MNI-152 standard space and 4mm full-width-at-half-maximum (FWHM) smoothing. Because most of the structural images used for the preprocessing were obtained in the second MR session, they were first registered to the structural scan obtained during the resting-state session using a linear rigid body transformation.

On the group level, resting-state networks were constructed using an ICA restricted to 30 independent components (ICs) and dual regression to retrieve single subjects’ networks [9]. Obtained ICs were inspected for correspondence with canonical resting-state networks [9,54,58] and those representing group level noise (e.g., white matter (WM) or cerebrospinal fluid (CSF)) were excluded from further analysis.

Because rsFC differences between cLBP patients and healthy controls in the present sample were dependent on age, as indicated by a significant age by cohort interaction [25], group differences in rsFC independent of age were not meaningful to interpret and therefore not assessed in the present study. Instead, associations between rsFC and indicators of sensitization were examined within the cLBP group only. For this, separate models for each indicator of peripheral, spinal, and supraspinal sensitization were conducted using a correlation design while correcting for age and sex. To ensure that associations with rsFC reflect hypersensitivity in the specific body areas, rather than overall pain sensitivity, the average pain intensity of back pain over the previous four weeks was included as a covariate of no interest in all analyses. Furthermore, it was assessed whether pain experienced during the MRI scan was associated with rsFC. If significant associations were observed, pain during the scan was included as an additional covariate.

Both contrasts (positive and negative effects of indicators) were tested using non-parametric permutation tests (5000 permutations) with FSL randomise [70]. Multiple comparison correction was performed using threshold-free-cluster-enhanced (TFCE) [59], family-wise-error (FWE) rate. Parameter estimates (PEs) of significant clusters were extracted as β-values for visualization.

### 6. Statistical analysis

Statistical analysis was conducted in R version 4.5 for Windows. A p-value < 0.05 was considered statistically significant. Normality of raw data was assessed by visual inspection of histograms and quantile-quantile (QQ)-Plots. Differences in demographic information were analyzed using two-sample t-test for parametric data, Wilcoxon rank sum test for non-parametric data, or Chi-square test in case of categorical data, i.e., sex.

To assess if potential indicators of sensitization were significantly altered in cLBP, the analyses of the previously published QST study [56] were repeated because the present subsample differed from the original sample (45 vs. 59 cLBP patients, respectively). The QST data was z-scored to the matched healthy controls and tested for significant gain of function by comparing against an ideal z-value distribution using z-tests. To avoid missing potential indicators of sensitization, the standard significance threshold of 0.05 was maintained rather than applying the more conservative threshold, which is sometimes used for z-tests [62], including the previously published QST study [56].

For NRS4 Pressure and PCS scores, differences between cLBP patients and healthy controls were assessed using a two-sample t-test for parametric data, or Wilcoxon rank sum test for non-parametric data. Because the WPI was assessed only in patients and all patients were expected to report pain in at least one body region, i.e., the low back, WPI scores were tested for significant deviation from a value of 1 using a Wilcoxon signed-rank test.

## Results

### 1. Participants

Out of 64 recruited cLBP patients, three patients were excluded due to non-compliance and 16 patients did not wish to participate in the MRI. Thus, data of 45 (25 female) cLBP patients was analyzed in the present study. Additionally, psychophysical and questionnaire data of 34 age- and sex-matched healthy controls (35 recruited, one excluded due to abnormal sensory findings; 19 female) was used to identify indicators for peripheral, spinal and supraspinal sensitization. Demographic information, clinical characteristics, and pain experienced during the scan are reported in Table 1. Patients did not differ from healthy controls in age (t (70.4) = 0.58, p = 0.57), sex distribution (χ² < 0.01, p = 1), or HADS anxiety scores (W = 882.0, p = 0.25). HADS depression scores were significantly higher in patients compared to healthy controls (W = 1083.0, p < 0.01).

**Table 1.** Participant characteristics. Parametric data are presented as mean and standard deviation, non-parametric data as median and interquartile range, and categorical data as absolute numbers and percentages. Average pain intensity for the patients refers to the last four weeks. CLBP, chronic low back pain; HADS, Hospital Anxiety and Depression Scale; IQR, interquartile range; NRS, numerical rating scale; SD, standard deviation.

|  | Chronic low back pain | Healthy controls |
|---|---|---|
| Number of participants | 45 | 34 |
| Age [years]; mean, SD | 52.7, 16.73 | 50.5, 17.11 |
| Sex; number, % females | 25, 55.56% | 19, 55.88% |
| HADS Anxiety; median, IQR | 4, 4 | 3, 3.75 |
| HADS Depression; median, IQR | 3, 5 | 1, 2 |
| Pain during the scan (NRS); median, IQR | 0, 4 | 0, 0 |
| Average pain intensity (NRS); median, IQR | 4, 2 |  |
| Pain duration [months]; median, IQR | 106.0, 188.25 |  |

2. Indicators of peripheral, spinal and supraspinal sensitization in chronic low back pain Patients showed significantly increased z-scores of MPS in AD (mean: 0.887, SD = 1.48, z = 5.95, p < 0.001) and CON (0.454, SD = 1.05, z = 3.05, p = 0.002) compared to an ideal z-distribution, indicating mechanical hypersensitivity in AD and CON. In addition, patients showed significantly decreased NRS4 pressure in MP (median (IQR): 5 (4.5) vs. 8.25 (3), W = 438, p = 0.001) and CON (4 (2.62) vs. 6 (4.62), W = 446, p = 0.002) compared to healthy controls, indicating pressure hypersensitivity in MP and CON.

None of the other psychophysical outcome measures showed a significant gain of function (Supplementary Material Table S2).

Furthermore, WPI scores were significantly higher than 1 (4 (4), V = 666, p < 0.001), indicating more than one painful body region in cLBP patients. Additionally, PCS scores were significantly increased in patients compared to healthy controls (10 (17) vs 1.5 (8), W = 1185.5, p < 0.001), indicating higher pain catastrophizing in cLBP. Thus, MPS in AD and CON, NRS4 in MP and CON, WPI scores and PCS scores were correlated with rsFC in cLBP (Figure 1).

### 3. Hypersensitivity in control, but not most painful or adjacent area, was associated with resting-state functional connectivity

24 ICs aligned with canonical resting-state networks and were tested for significant effects with indicators for sensitization. The remaining 6 IC were considered group level noise and were excluded from further analysis.

A significant effect of MPS in CON was detected on rsFC between default mode network (DMN; IC 01) and a brain region located in the anterior insula (p < 0.05, TFCE enhanced FWE correction). Analysis of PEs revealed a positive effect of MPS, indicating that cLBP patients with higher mechanical hypersensitivity in CON show higher rsFC between the DMN and the anterior insula (Figure 2, Table 2).

**Figure 2:**
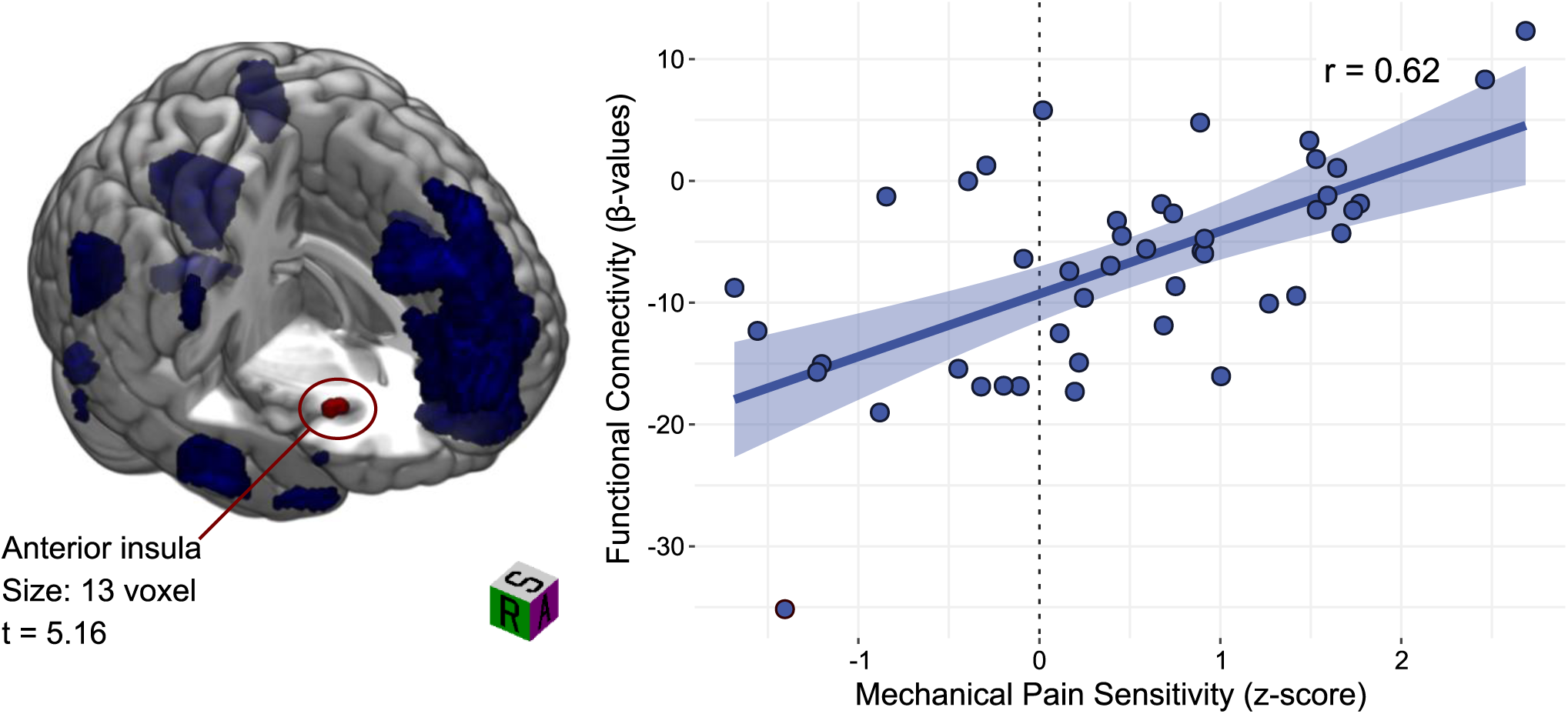
RsFC between default mode network and anterior insula is related to mechanical pain sensitivity in CON of cLBP patients. **A:** Brain region showing higher rsFC with default mode network with increasing MPS, red color indicates significant clusters (p < 0.05, TFCE-FWE corrected), blue color indicates group-level IC maps. **B:** Parameter estimates extracted from significant cluster in relation to mechanical pain sensitivity in CON, raw values (dots), with fitted mean within cohort (solid lines) and 95% confidence intervals (shaded areas). The correlation coefficient refers to Pearson’s r, was calculated post hoc, and is provided for descriptive purposes only. It should be interpreted with caution due to non-independence [66]. CON, control area; cLBP, chronic low back pain, rsFC, resting-state functional connectivity.

**Table 2:** Brain regions associated with indicators of supraspinal sensitization. Resting-state networks and brain regions showing significant rsFC associations with indicators for supraspinal sensitization are listed under the respective indicator. For each cluster, peak t-values, TFCE enhanced FWE corrected p-values, peak coordinates in MNI space, and cluster size in number of voxels is reported. Anatomical labels were assigned using the FSL atlasquery function based on Jülich Histological Atlas (where available) or the Harvard Oxford Atlas. CON, control area; IC, independent component; L, left; M1, primary motor cortex; R, right; S1, primary somatosensory cortex; S2, secondary somatosensory cortex

| Network | Cluster | Brain Region | Side | MNI Coordinates |  |  | Cluster Size | Maximum T-value | P-value |
|  |  |  |  | x | y | z |  |  |  |
|---|---|---|---|---|---|---|---|---|---|
| Mechanical Pain Sensitivity in CON |  |  |  |  |  |  |  |  |  |
| Default Mode (IC 01) | 1 | Insula cortex, Orbital frontal cortex | R | 36 | 22 | -2 | 13 | 5.16 | 0.022 |
| NRS4 Pressure in CON |  |  |  |  |  |  |  |  |  |
| Dorsal attention (IC 04) | 1 | Superior frontal gyrus | L | -16 | 10 | 60 | 2 | 6.31 | 0.046 |
| Default Mode (IC 13) | 1 | Middle occipital gyrus | R | 46 | -72 | 18 | 24 | 5.64 | 0.007 |
| Widespread Pain Index |  |  |  |  |  |  |  |  |  |
| IC 09 | 1 | Visual cortex | L, R | -2 | -92 | 14 | 11 | 5.2 | 0.03 |
| Pain Catastrophizing Scale |  |  |  |  |  |  |  |  |  |
| Sensorimotor (IC 06) | 1 | M1, premotor cortex, S1 | R, L | 26 | -30 | 60 | 1579 | 5.25 | 0.007 |
|  | 2 | S1, premotor, M1 | L | -48 | -22 | 56 | 187 | 4.89 | 0.019 |
|  | 3 | Superior parietal lobule, S1, M1 | R | 16 | -46 | 64 | 37 | 3.68 | 0.039 |
|  | 4 | Thalamus | R | 6 | -18 | 12 | 11 | 5.28 | 0.033 |
|  | 5 | Premotor cortex, M1 | R, L | 2 | -12 | 60 | 11 | 3.68 | 0.045 |
|  | 6 | Frontal pole, superior frontal gyrus | R | 12 | 36 | 48 | 9 | 6.09 | 0.027 |
|  | 7 | M1, premotor cortex, S1 | L | -38 | -18 | 58 | 4 | 3.41 | 0.048 |
|  | 8 | Superior parietal lobule | L | -8 | -24 | 42 | 3 | 4.01 | 0.048 |
|  | 9 | Superior parietal lobule, M1, S1 | R | 6 | -48 | 70 | 2 | 3.34 | 0.048 |
| Sensorimotor (IC 12) | 1 | S1, M1, Inferior parietal cortex | L | -58 | -10 | 42 | 19 | 4.51 | 0.04 |
| Sensorimotor (IC 19) | 1 | Inferior parietal lobule, S1, S2/Parietal operculum | L | -52 | -32 | 48 | 356 | 4.96 | 0.025 |
|  | 2 | Broca's area, S1, Premotor cortex | L | -58 | 10 | 22 | 9 | 4.46 | 0.046 |
|  | 3 | Premotor cortex, S1, M1 | L | -56 | -8 | 46 | 8 | 3.83 | 0.047 |
|  | 4 | S1, M1, superior parietal lobule | L | -36 | -38 | 68 | 6 | 3.11 | 0.049 |
|  | 5 | Broca's area | L | -52 | 32 | -6 | 3 | 4.78 | 0.047 |

Furthermore, a significant effect of NRS4 pressure in CON was detected on rsFC between DMN (IC 13) and a brain region located in the middle occipital gyrus, as well as within the dorsal attention network (DAN; IC 04; all p’s < 0.05, TFCE enhanced FWE correction). Analysis of PEs revealed a negative effect of NRS4 pressure, indicating cLBP patients with higher pressure hypersensitivity in CON show higher rsFC between DMN and middle occipital gyrus, as well as within the DAN (Table 2). No brain regions showed a significant effect in the opposite contrasts (i.e., negative effect of MPS or positive effect of NRS4 pressure, respectively).

There was no significant effect of NRS4 pressure in MP nor MPS in AD on rsFC in either contrast (all p’s > 0.05, TFCE enhanced FWE correction), indicating that hypersensitivities in MP and AD are not related to rsFC of the assessed resting-state networks.

In addition, a significant effect of WPI score was detected on rsFC within IC 09, a parietal attention-related component overlapping dorsal and ventral attention networks (p < 0.05, TFCE enhanced FWE correction). Analysis of PEs revealed a negative effect, indicating that cLBP patients with a higher number of painful body regions show a lower rsFC within this component (Table 2). No brain regions showed a significant effect in the opposite contrasts.

### 4. Higher pain catastrophizing is associated with higher resting-state functional connectivity of the sensorimotor network

A significant effect of PCS scores was detected on rsFC within three different ICs, all aligning with the sensorimotor network (SMN; IC 06, IC 12, IC 19), as well as between SMN (IC 06, IC 19) and brain regions located in thalamus, frontal pole, posterior cingulate cortex, Broca’s area, premotor cortex and inferior frontal gyrus (p < 0.05, TFCE enhanced FWE correction). Analysis of PEs revealed a consistently positive effect of PCS scores across all clusters, indicating that cLBP patients with higher pain catastrophizing show increased rsFC of the SMN (Figure 3, Table 2).

**Figure 3:**
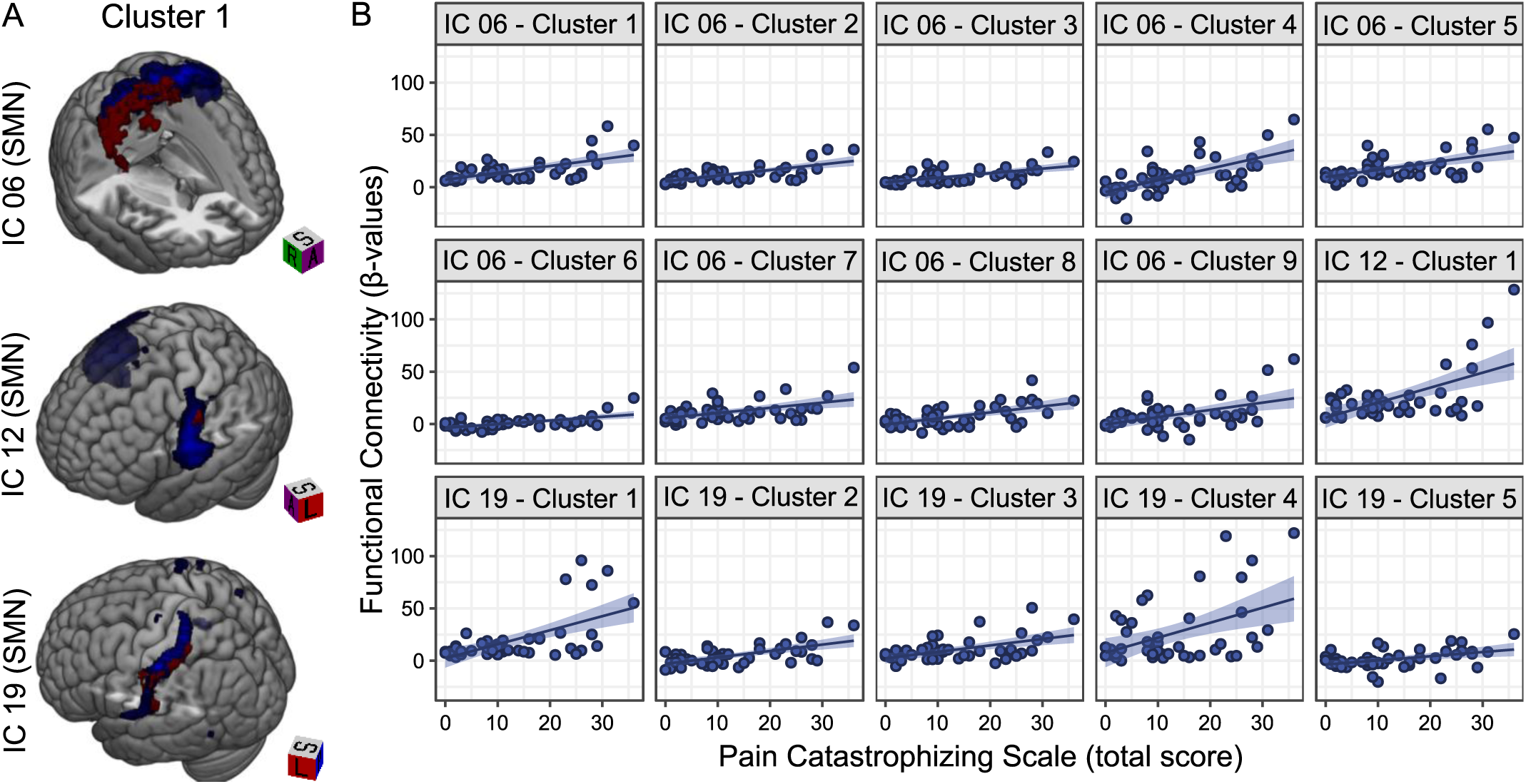
Pain catastrophizing is consistently related to rsFC of the sensorimotor network in cLBP patients. **A:** Brain regions within three ICs resembling the sensorimotor network showing an effect of PCS score on rsFC, red color indicates significant clusters (p < 0.05, TFCE-FWE corrected), blue color indicates group-level IC maps **B:** Parameter estimates extracted from significant clusters in relation to PCS scores, raw values (dots), with fitted mean within cohort (solid lines) and 95% confidence intervals (shaded areas). IC, independent component; PCS, pain catastrophizing scale, SMN, sensorimotor network.

## Discussion

The present study investigated whether rsFC in cLBP is related to peripheral, spinal and supraspinal sensitization, indicated by hypersensitivities in three different body areas and questionnaire scores previously associated with sensitization. Higher mechanical and pressure hypersensitivity in CON was associated with higher rsFC between the DMN and brain regions in the anterior insula and the middle occipital gyrus, as well as within the DAN. In contrast, no association was found with hypersensitivities in MP or AD. Furthermore, higher PCS scores were associated with higher rsFC of the SMN.

Since hypersensitivity in remote body regions is unlikely to be explained by peripheral or spinal mechanisms alone [3,22], the observed correlation of rsFC between the DMN and the anterior insula with hypersensitivity in CON suggests that rsFC is related to supraspinal sensitization. This in line with previous studies showing that rsFC of the salience network, of which the anterior insula is a part, is associated with indicators of supraspinal sensitization, specifically widespread pain in chronic pelvic pain patients[37] and pain sensitivity in patients with chronic widespread pain [67]. In addition, rsFC between the anterior insula and the DMN has been associated with clinical pain intensity in fibromyalgia [44], knee osteoarthritis [6,14], complex regional pain syndrome (CRPS) [6], and chronic back pain [6]. In the present study, all analyses were controlled for average pain intensity during the last four weeks, and pain intensity during the scan was not associated with rsFC. Thus, rsFC of the salience network, and its key regions such as anterior insula, may be associated with supraspinal sensitization beyond perceived pain intensity, at least in predominantly nociceptive pain phenotypes. The salience network is responsible for monitoring interoceptive and external signals, evaluate their homeostatic relevance, and initiate switching to executive processes [53,54], whereas the DMN is generally deactivated during tasks, and typically anticorrelated with salience and attention-related networks [2,20,47,60]. Therefore, an increased rsFC between the salience network and the DMN might indicate that supraspinal sensitization is associated with hypervigilance towards pain-related information. In fact, pain-related hypervigilance is often reported in chronic pain conditions [48,52,64], and rsFC as well as activity of the anterior insula have been associated with kinesiophobia [28] and threat-related pain modulation [69], two phenomena closely related to pain hypervigilance [40]. Moreover, amplitude of low frequency fluctuation in the anterior insula [18], as well as regional homogeneity in the anterior cingulate cortex [74], another key region of the salience network, have been associated with pain vigilance scores, further supporting this hypothesis.

Additional associations between rsFC and hypersensitivity in CON were found within the DAN and between the DMN and the middle occipital gyrus, a key region of the DAN [16]. Considering the DAN is functionally related to the salience network, these findings may reflect overlapping mechanisms.

In contrast to CON, mechanical hypersensitivities in MP and AD were not correlated with rsFC. This indicates that, based on the indicators used in the present study, there was no evidence that peripheral or spinal sensitization contributes to associations with cerebral rsFC (see Supplementary Material Figure S2 for model PEs of mechanical hypersensitivities in MP and AD). Given that supraspinal sensitization presumably affects all body areas similarly, it could also contribute to hypersensitivity in MP and AD, and thus to associations with rsFC. Their absence might indicate that these supraspinal influences are masked by peripheral and spinal mechanisms. To the best of our knowledge, no previous study has investigated rsFC in relation to hypersensitivities in three body areas allowing to differentiate peripheral, spinal, and supraspinal processes. A study assessing pressure pain thresholds in the MP of non-specific and whiplash-associated chronic neck pain patients observed associations with rsFC between the superior parietal and the motor cortex [13]. Notably, these associations were strongest, and, in part, only significant in the whiplash-associated subgroup. Additionally, rsFC was associated with mechanical sensitivity in the lumbar region and the leg in patients with low back–related leg pain caused by discogenic compression [68]. These studies indicate that rsFC might only be related to peripheral sensitization if there is a sufficiently strong peripheral nociceptive source, which may not have been the case in the present sample.

Studies investigating brain responses after experimentally-induced central sensitization in healthy participants, traditionally attributed to spinal mechanisms, have reported increased evoked activity in several brain regions, including somatosensory cortices [73], brainstem [39,73], thalamus [39,73], and prefrontal cortex [8,43,55]. While some of these effects may reflect the concomitant increase in acutely perceived pain, preclinical literature and human studies controlling for perceived pain demonstrate the involvement of brainstem regions in spinal sensitization models [39,66]. A potential explanation for why brainstem involvement was not observed in the present study could be that these models rely almost exclusively on afferent input. This raises the question whether the locus of the driver, i.e., afferent (bottom-up) versus efferent (top-down), might be more relevant for sensitization than its anatomical level, i.e., peripheral, spinal, or supraspinal. While the findings of the present study would be compatible with such a concept and potentially link rsFC alterations to efferent- rather than afferent-driven sensitization, the cross-sectional design cannot provide evidence for this. Instead, longitudinal and interventional studies are needed to support this concept.

In sum, the present study found no evidence of cerebral rsFC associations with indicators of peripheral or spinal sensitization, suggesting that the observed rsFC between the DMN and anterior insula, as well as DAN might be more specifically related to supraspinal sensitization. This is supported by the model parameter estimates (Figure S1), indicating that the absent association between hypersensitivity in MP and AD and rsFC of these connections was related not only to high variability but also to smaller effect sizes than in CON.

In addition to mechanical hypersensitivities, pain catastrophizing scores were associated with rsFC, in particular with rsFC of the SMN. These findings are in line with previous reports in complex regional pain syndrome showing that PCS scores correlated with rsFC of SMN [26]. Other studies also reported associations of pain catastrophizing with rsFC of DMN or central executive network in patients with anterior knee pain [51], chronic temporomandibular disorder [36] and cLBP [31]. Notably, one brain region showing increased rsFC with the SMN in relation to PCS scores in the present study was the thalamus, where nociceptive signals of the spinothalamic tract are relayed to cortical targets [34]. Although the component resembling the SMN mainly comprised S1/M1, its spatial map also included the posterior insula, the major cortical target of nociceptive spinothalamic tract projections (see supplementary material for a map of IC 06, Figure S1) [17]. Therefore, the present findings may indicate that higher pain catastrophizing is associated with increased processing of ascending nociceptive signals on a thalamo-cortical level and might point to a neurobiological mechanism contributing to catastrophizing-related pain facilitation.

Although rsFC of sensorimotor cortex, which is part of the SMN [16], has previously been associated with widespread pain [37], the present results showed that hypersensitivity in CON and PCS scores were related to different resting-state network types. Hypersensitivity in CON was associated with attentional and salience-related networks, whereas pain catastrophizing was related to the SMN. This suggests that hypersensitivity and pain catastrophizing may capture distinct dimensions relevant to pain amplification and should not be treated as interchangeable indicators of supraspinal sensitization.

## Limitations

The present study assumes that hypersensitivity in the three assessed body areas can be interpreted as indicators of peripheral, spinal, and supraspinal sensitization. It remains possible that hypersensitivity in the MP and AD may be partly influenced by supraspinal mechanisms. However, such supraspinal contributions would have increased the likelihood of observing associations between rsFC and hypersensitivity in MP and AD, thereby increasing the risk of false-positives rather than false-negatives. Hence, this limitation likely does not explain the absence of an rsFC association with hypersensitivity in MP and AD.

## Conclusions

In the present study, indicators of supraspinal sensitization, but not peripheral or spinal sensitization, were associated with rsFC in cLBP. These findings suggest that, although spinal and supraspinal sensitization are often collectively subsumed under the term central sensitization, they represent distinct phenomena. The networks and brain regions identified in the present study are consistent with previous reports and point to an involvement of salience-related processes and potential hypervigilance in supraspinal sensitization. Thus, future studies could investigate whether mindfulness-based or other attention-focused interventions affect psychophysical indicators of supraspinal sensitization. Furthermore, while hypersensitivity was associated with rsFC of attention and salience networks, pain catastrophizing was associated with rsFC of the SMN. This suggests that hypersensitivity and pain catastrophizing reflect distinct brain-related processes, with both being linked to supraspinal sensitization. Longitudinal studies are needed to clarify whether these processes develop independently or whether one precedes the other.

## Data Availability

All data produced in the present study are available upon reasonable request to the authors

## Acknowledgments

This study was funded by the Clinical Research Priority Program ‘PAIN’ of the University of Zurich. L.S. was supported by the Theodor und Ida Herzog-Egli Stiftung and is affiliated with the Center for Neuroplasticity and Pain (CNAP), inaugurated by the Danish National Research Foundation (DNRF121) and is supported by a Swiss National Science Foundation Postdoc.Mobility Fellowship (P500-3_235289/1). We thank all participants who took part in the study. Additionally, we thank Balgrist Campus and the Swiss Center for Musculoskeletal Imaging for their support and providing the infrastructure to perform the present study.

