## Supplementary material for "From periphery to brain in chronic low back pain: The relation of sensitization and resting-state functional connectivity"

Corresponding author: Madeleine Hau, [madeleine.hau@balgrist.ch](mailto:madeleine.hau@balgrist.ch)

|  | cLBP patients | Healthy controls | Test statistic | P value |
| --- | --- | --- | --- | --- |
| Indicator for Supraspinal Sensitization | | | | |
| **NRS4 Pressure CON** | **4 (2.62)** | **6 (4.62)** | **W = 446** | **0.002** |
| **MPS CON** | **0.454, SD= 1.05** |  | **z = 3.0472** | **0.002** |
| PPT CON | 0.0845, SD=1.42 |  | z = 0.56654 | 0.571 |
| CPT CON | -0.245, SD=1.09 | loss of function (not indicative of sensitization), no statistical test performed | | |
| HPT CON | -0.261, SD=1.06 |  |  |  |
| MPT CON | -0.102, SD=1.33 |  |  |  |
| WUR CON | -0.197, SD=1.12 |  |  |  |
| **PCS** | **10 (17)** | **1.5 (8)** | **W = 1185.5** | **< 0.001** |
| **WPI** | **4(4)** |  | **V = 666** | **< 0.001** |
| Indicator for Spinal Sensitization | | | | |
| **MPS AD** | **0.887, SD=1.48** |  | **z = 5.9515** | **< 0.001** |
| MPT AD | 0.156, SD= 1.07 |  | z = 1.0494 | 0.294 |
| PPT AD | -0.032, SD=0.880 |  | z = -0.21247 | 0.832 |
| WUR AD | -0.194, SD= 1.03 | loss of function (not indicative of sensitization),  no statistical test performed | | |
| Indicator for Peripheral Sensitization | | | | |
| **NRS4 Pressure MP** | **5 (4.5)** | **8.25 (3)** | **W = 438** | **0.001** |
| MPS MP | 0.23, SD=1.04 |  | z = 1.5995 | 0.120 |
| PPT MP | 0.225, SD= 1.19 |  | z = 1.5092 | 0.131 |
| CPT MP | -0.55, SD=1.31 | loss of function (not indicative of sensitization),  no statistical test performed | | |
| HPT MP | -0.105, SD=1.07 |  |  |  |
| MPT MP | -0.204, SD=1.11 |  |  |  |
| WUR MP | -0.272, SD=0.963 |  |  |  |

**Table S2: Preselection of indicators for sensitization for correlation with rsFC.** QST measures were z-scored with respect to the matched healthy controls. Positive values indicate gain of function, negative values indicate a loss of function. Values are presented as mean z-score across patients, SD and, Z and p values from z-tests (against ideal z distribution). For NRS4 Pressure, PCS score and WPI score values are presented as median, interquartile range, and W or V, and p values from Wilcoxon's test (compared to matched healthy controls). Bold font indicates that measures reached statistical significance and were included in the rsFC analysis. AD, adjacent area; CON, control area; CPT, cold pain threshold; HPT, heat pain threshold; MP, most painful area; MPT, mechanical pain threshold; MPS, mechanical pain sensitivity; NRS4 Pressure, amount of pressure needed to induce a pain intensity of 4/10; WUR, wind-up ratio.

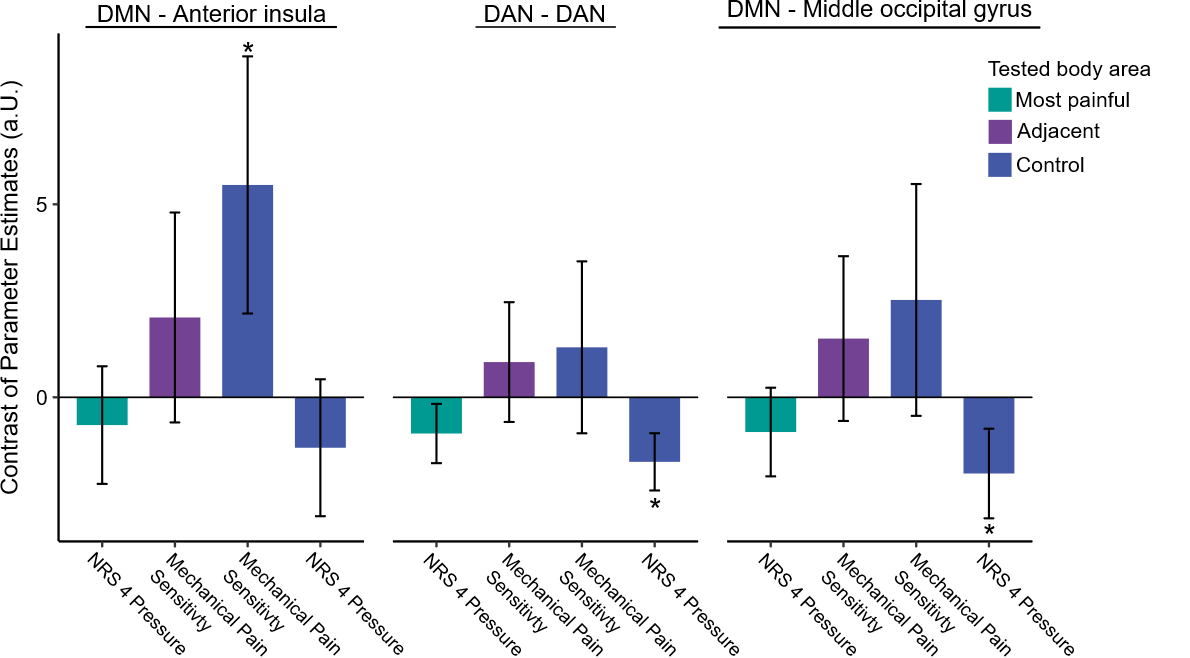

**Figure S1: Effect sizes of the association between rsFC and hypersensitivity in most painful, adjacent and control area within connections linked to supraspinal sensitization.** Effect sizes are indicated by model parameter estimates, bars show the mean contrast of parameter estimates for the association between rsFC and each hypersensitivity measure in the most painful, adjacent and control area; error bars indicate 95% confidence intervals. Model parameter estimates were extracted from connections that showed a significant association with hypersensitivity in control area (indicated with *). Therefore, the control area estimates serve as a reference against which effect sizes in most painful and adjacent areas can be compared. E.g., for rsFC between DMN and anterior insula, the effect size of hypersensitivity on rsFC was about two to three times larger for mechanical pain sensitivity in the control than in most painful and adjacent areas. DAN, dorsal attention network; DMN, default mode network; *, p < 0.05 in in permutation tests

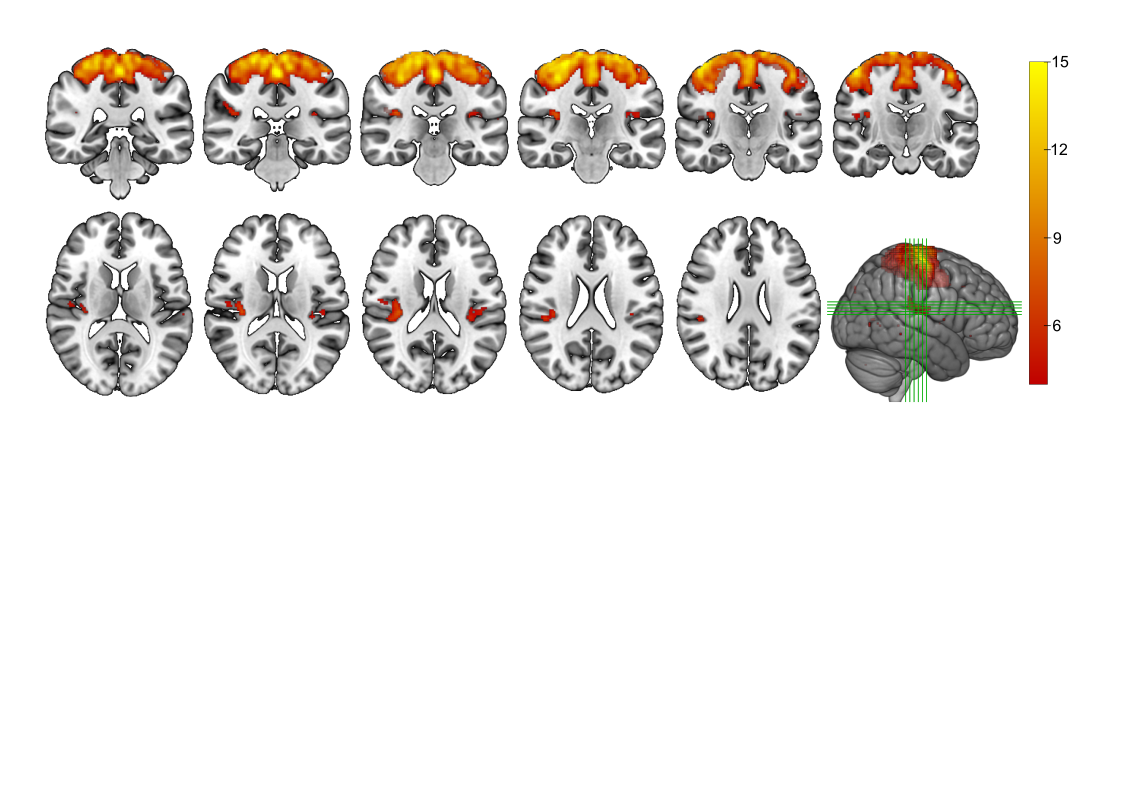

**Figure S2: Spatial map of independent component 06 resembling the sensorimotor network.** Independent component was obtained using intendant component analysis restricted to 30 components. Color bar indicates resting-state functional connectivity as T values.
